# Implementing a Longitudinal Field-to-Biobank System in a Humanitarian Setting: Operational Performance and Adaptations in Rohingya Refugee Camps and Host Communities in Bangladesh

**DOI:** 10.64898/2026.11.30.26369252

**Authors:** Eamam Hossain, Md Shakil Ahamed, Elisa Ugarte, Mary Caroline Hiott, Kazi Istiaque Sanin, Md Sajjadur Rahman, Mahbub Elahi, Md Mukter Hossain, Bharati Roy, Goutam Kumar Dutta, Alice Wuermli, Fahmida Tofail

## Abstract

Biospecimen collection supports research on biological pathways linking adversity, stress, and health outcomes, but in humanitarian settings it is constrained by limited infrastructure, fragile cold-chain systems, difficult field access, and sociocultural and ethical barriers. Implementing a Longitudinal Field-to-Biobank System in a Humanitarian Setting: Operational Performance and Adaptations in Rohingya Refugee Camps and Host Communities in Bangladesh. This study evaluates the implementation and operational performance of a longitudinal field-to-biobank system in a humanitarian setting, characterizes barriers encountered across the biospecimen pathway, and documents the adaptations introduced in response. This implementation case study was embedded within an ongoing longitudinal cohort across eight Rohingya camps and surrounding host communities. Pregnant women were recruited from February 2023 to March 2024, with follow-up through April 2025, enrolling 2,888 pregnant women, 851 husbands, and 525 children aged 3-5 years. Women recruited during the first or second trimester received a third-trimester visit and postnatal assessments at 28 days and 6 months. Biospecimen collection included adult and infant saliva and buccal swabs. Operational challenges and adaptations were recorded through supervisory observations, field-team feedback, and operational, temperature, supply, device, and biospecimen records. Descriptive statistics summarized collection success and cold-chain efficacy. Cold-chain performance was examined across early and subsequent implementation periods to characterize changes in system performance following iterative operational adaptations. Out of 15,351 saliva collection attempts, 14,828 (96.6%) succeeded, producing 40,174 aliquots; of 6,848 buccal-swab attempts, 6,720 (98.1%) succeeded. Cold-chain performance differed markedly between the early and subsequent implementation periods: field-storage temperatures within the 2-8°C target range increased from 40.3% during February-July 2023 to 95.6% during August 2023-April 2025, while laboratory-arrival temperatures within range increased from 25.1% to 92.0%. Overall, 12,977 of 15,351 saliva collection attempts (84.5%) resulted in specimens achieved the study’s predefined cold-chain compliance criteria (2-8°C) at both field storage and laboratory arrival. Participant-level pre-analytical factors recorded before collection were infrequent (≤1.1% of attempts for food, drink, or toothbrushing within 60 minutes), although medication use within 12 hours (21.7%) and same-day tobacco use (8.2%) were common. Key barriers included betel-nut chewing, morbidity, infant distress, transport constraints, difficult terrain, unstable electricity, and limited cold-chain infrastructure. Adaptations included community engagement, flexible scheduling, same-day processing, temperature monitoring, backup power, and redundant transport and storage procedures. Large-scale longitudinal biospecimen collection and biobanking can be implemented successfully in humanitarian settings when operational performance is monitored and procedures are iteratively adapted to cultural, logistical, and infrastructural constraints. Findings underscore the importance of designing biospecimen systems as integrated field-to-biobank pathways with built-in redundancy, real-time monitoring, and capacity for adaptation. These principles may inform biomarker and molecular research with displaced and other populations in resource-constrained settings.

## 1 Introduction

Globally, about 122.6 million people were forcibly displaced by mid-2024 due to persecution, conflict, violence, and severe disturbances to public order [1]. This total included roughly 43.7 million refugees and 4.4 million stateless people [1]. Many forcibly displaced people live in resource-constrained settings characterized by compounded political, environmental, and social stressors and limited basic services. The Rohingya constitute one of the world’s largest stateless populations and face severe restrictions on basic rights, including education, healthcare, employment, and freedom of movement [1]. Bangladesh hosts over one million Rohingya refugees from Myanmar, representing one of the largest and most protracted refugee crises globally [2].

In humanitarian settings, inadequate infrastructure and disrupted healthcare systems create major obstacles to biomedical research participation. However, biological specimens can be essential for understanding disease mechanisms and analyzing biological pathways through which chronic stress, trauma, adversity, and resilience become associated with health and development over time [3]. Biospecimens also allow for analyses of genetic variation, protein expression, metabolic processes, and cellular responses, thereby extending epidemiology and population-health research beyond self-report and clinical observation [4]. Including displaced populations in biomarker research is a methodological challenge and a priority for equity in global health research, as these populations are rarely represented in omics studies [5,6].

The scientific significance of these specimens depends on collection, proper handling, safe transportation, and effective biobanking methods that reduce pre-analytical errors, preserve specimen integrity, and facilitate valid and consistent downstream analyses [7,8]. Meeting these requirements can be notably challenging in humanitarian contexts, where access to the field, electricity, transport, environmental factors, and laboratory facilities might be unstable. Despite increasing attention to the health effects of forced displacement, evidence from large-scale longitudinal studies integrating biomarker collection in fragile humanitarian settings remains limited [9,10]. Previous studies have demonstrated the feasibility of collecting biological measures in displaced populations, including saliva and hair-based biomarkers, but such studies remain relatively rare and typically face limitations in scale, duration, or biobanking infrastructure [11,12].

In these contexts, disruptions in collection timing, contamination control, temperature maintenance, and transport can compromise pre-analytical quality and reduce the reliability of downstream laboratory results. The challenge is therefore not simply to obtain a biospecimen, but to maintain an integrated chain from participant preparation and household collection through processing, transport, storage, and eventual analysis.

Studies in Jordan, Ethiopia, and South Asia indicate that biological-specimen research with displaced and conflict-affected populations requires community trust, context-sensitive ethical practices, and adaptable field logistics [10,13,14]. Yet many projects are cross-sectional and do not require the repeated household follow-up, specimen preservation, and biobanking infrastructure needed to examine developmental or longitudinal processes. Research with forcibly displaced Rohingya in Cox’s Bazar has addressed mental health, nutrition, and infectious disease prevention [15,16], but evidence on the implementation and performance of longitudinal, biomarker-ready biospecimen systems in this setting remains limited. In particular, little is known about how such systems perform operationally as field teams identify and respond to failures in collection, cold-chain maintenance, transport, and storage under humanitarian conditions.

To address this gap, the present study examines the implementation of a longitudinal biospecimen collection and biobanking system in Rohingya camps and surrounding host communities in Cox’s Bazar, Bangladesh. The system paired community-informed practices supporting consent, trust, and voluntary participation with procedures for repeated household collection, specimen preservation, transport, and long-term storage [17,18]. We use operational records and performance indicators collected over more than two years of implementation to characterize barriers, document the adaptations introduced in response, and assess performance across the field-to-biobank pathway. In doing so, we distinguish context-specific solutions from implementation principles that may be transferable to biospecimen research in other humanitarian and resource-constrained settings.

## 2 Study Aims

This study evaluates the implementation and operational performance of a longitudinal biospecimen collection and biobanking system in the Rohingya refugee and host-community context in Cox’s Bazar, Bangladesh. Specifically, we (1) characterize operational, sociocultural, logistical, and cold-chain barriers affecting the field-to-biobank pathway; (2) document the mitigation measures and protocol adaptations introduced in response; and (3) assess specimen-collection success, pre-analytical suitability, and cold-chain performance over the implementation period. We further identify implementation principles that may inform longitudinal biospecimen research in other humanitarian and resource-constrained settings.

## 3 Methods

### 3.1 Study design and setting

This case study describes the implementation of a longitudinal biospecimen collection and biobanking system conducted as part of an ongoing prospective cohort study across eight Rohingya refugee camps and the surrounding host communities in Ukhiya Upazila, Cox’s Bazar, Bangladesh [17].

The cohort study was designed to advance understanding of how exposure to conflict, forced displacement, and related adversity may become biologically embedded during pregnancy and shape offspring development through multiple molecular and physiological pathways [17]. Repeated biospecimen collection was therefore needed to characterize biological processes across pregnancy and early infancy rather than at a single time point. Prior to implementing biospecimen collection, we conducted formative work to assess the ethical, cultural, and practical feasibility of collecting biological specimens in this setting, including consultation with local stakeholders and consideration of participant preferences and concerns. Ethical considerations that informed this formative work are described in [18]. Findings from this work informed the selection of minimally invasive specimen types and the development of context-appropriate collection and consent procedures.

We chose saliva as primary longitudinal specimen due to its non-invasive and repeatable collection in household from pregnant women, mothers, and very young infants, it provides material for proteomic, metabolomic, and other molecular analyses relevant to the study aims. Due to chemical stabilizers often utilized to preserve DNA in saliva might disrupt proteins and metabolites analyses, saliva was collected without these stabilizers and instead required timely processing and temperature-controlled handling to minimize pre-analytical degradation. Buccal swabs were collected as a complementary, dedicated source of genomic DNA. This combination allowed repeated collection of material suitable for multiple molecular applications without venous blood collection, while separating the requirements for DNA preservation from those required for proteomic and metabolomic analyses.

### 3.2 Participants and Follow-up

Participants were recruited from February 2023 to March 2024, with follow-up completed in April 2025. Pregnant women were identified through household listings. The study enrolled 2,888 pregnant women across the first, second, and third trimesters of pregnancy; 1,701 (58.9%) were older than 18 years, 988 (34.2%) were aged 16-18 years, and 199 (6.9%) were younger than 16 years. All participants were married, consistent with the prevalence of early marriage and childbearing in this setting [19]; married participants younger than 18 therefore provided their own informed consent without parental proxy, reflecting their adult social roles within the community. This approach, developed with input from the study’s IRBs, is discussed further in [18].

Husbands and existing children aged 3-5 years were recruited according to the cohort’s sampling strategy: husbands comprised a subsample of the enrolled pregnant women’s spouses, and existing children were enrolled only from non-primiparous women who had a child in this age range at the time of recruitment, for details on recruitment and sampling see [17]. One to three weeks after the initial recruitment of pregnant women, 851 of their husbands were enrolled and provided saliva and buccal swabs; additionally, 525 existing children aged 3-5 years provided a one-time buccal swab. Of 1,625 women enrolled during their first or second trimester, 1,375 were revisited in the third trimester and provided repeat saliva samples. Postnatal follow-up included saliva collection from mothers and saliva and buccal-swab collection from infants at 28 days (2,575 mothers; 2,584 infants), followed by saliva collection from 2,527 mothers and 2,551 infants at 6 months. The higher number of infant samples compared with maternal samples was due to a). twin births and b). a small number of mothers who declined saliva collection. Fig 1 summarizes recruitment and attrition, including losses due to miscarriage, stillbirth, migration, infant death, refusal, late notification, and other causes. The schedule of biospecimen and health-indicator collection is presented in S1 Fig.

**Fig 1.**
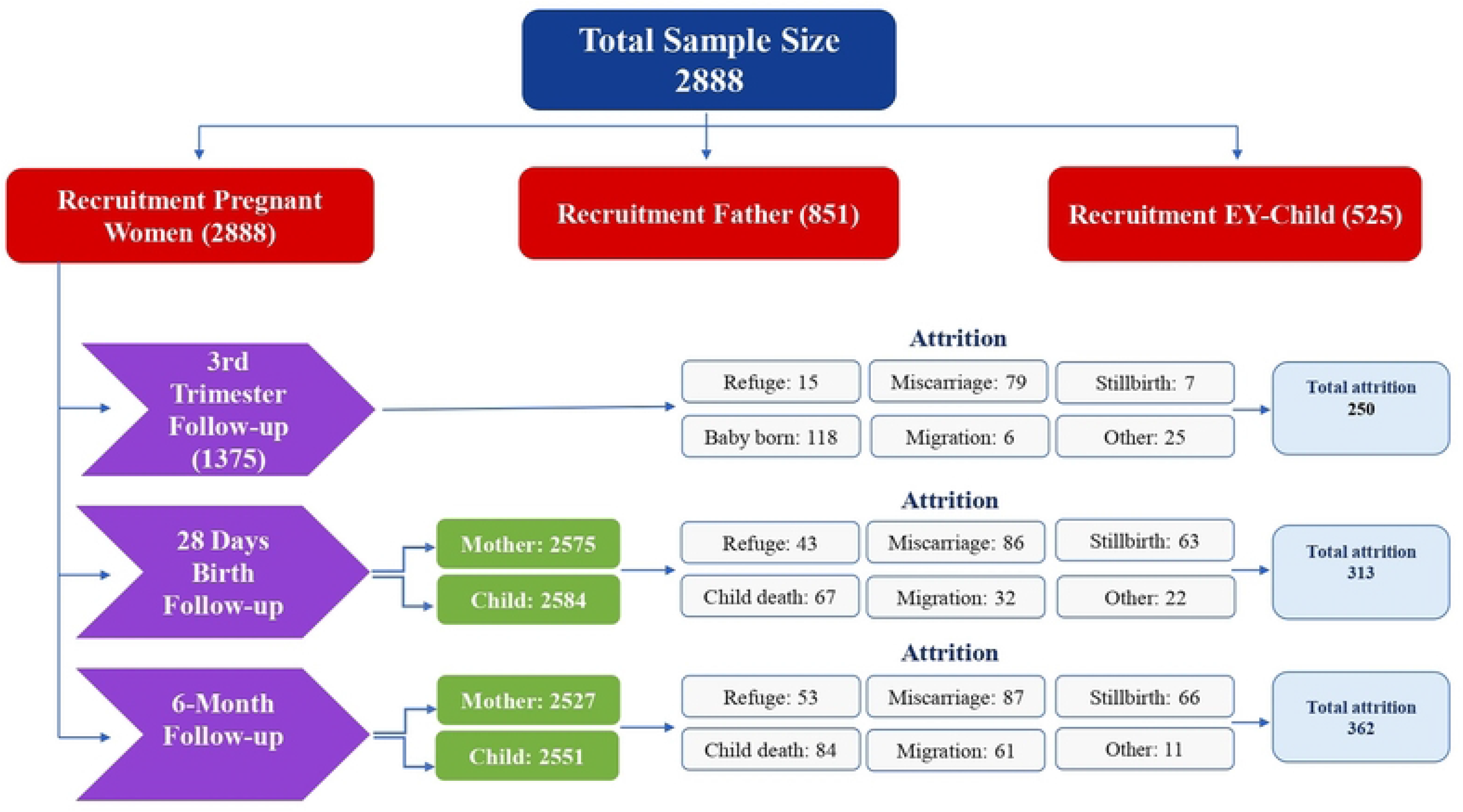
Specimen collection and participant attrition across study

### 3.3 Specimen collection and procedures

Saliva and buccal swabs were collected by trained medical technologists using standardized, non-invasive procedures. Adult saliva was collected by passive drool into pre-labeled cryogenic vials, and infant saliva was collected using SalivaBio infant swabs. Buccal specimens were collected using the iSWAB-DNA-250 collection kit. Participants received standardized instructions by phone before the visit to avoid food, beverages, toothbrushing, smoking, and betel-nut chewing for at least 60 minutes before specimen collection. Betel-nut chewing, oral injury, and visible blood contamination were documented as barriers to collection (S1 Table). At collection, medical technologists recorded pre-analytical factors, namely caffeinated drink, major meal, or toothbrushing within 60 minutes; dental treatment within 24 hours; medication use within 12 hours; and tobacco use on the day of sampling (S2 Table). Specimens were labeled with coded barcodes and transported to the field laboratory under temperature conditions specified by the protocol. Field collection ended at 15:30 to support same-day processing. Complementary health assessments included maternal and child anthropometry and maternal blood pressure, hemoglobin concentration, and blood glucose. Detailed collection procedures are provided in S1 Appendix (Section 1: Specimen Collection and Procedure). Participants were eligible for specimen collection if they had not consumed any food or beverages for at least 60 minutes prior to saliva or buccal swab collection. Participants having active oral illnesses or injuries, or who had received dental treatment within the preceding 24 hours, were excluded. Current use of oral antibiotics or antiseptic mouthwash was another exclusion factor for buccal swab collection. The overall biospecimen collection and sampling workflow is illustrated in S2 Fig.

### 3.4 Specimen processing and storage

At the field laboratory, saliva specimens were reconciled against collection records, processed under biosafety procedures, centrifuged at 5,000 rpm for 5 minutes, Saliva was aliquoted into up to three vials for adults and up to two vials for infants, according to available volume. A collection was considered successful when the full set of aliquots was obtained. Collections that gave insufficient sample volume were considered unsuccessful, but the specimen was kept, and stored at -20°C for approximately 20-25 days, within the period of up to four weeks over which salivary NMR metabolite profiles and proteins profiles have been reported to remain stable at -20°C [20,21]. Batches were then transferred from the field laboratory to the icddr,b Central Biorepository in Dhaka and stored at -80 °C. Until December 2023, batches were shipped in liquid-nitrogen dry shippers; from 7 December 2023, freezer vans were also used for large batches. Saliva aliquots were shipped from the icddr,b Dhaka, to the University of California, Davis, USA, for multi-omics analyses under a material transfer agreement (MTA) between icddr,b and the University of California, Davis, in effect from 1 November 2022 to 31 December 2024. The first batch (12,120 aliquots) was shipped on 10 October 2024 on dry ice, with temperature monitoring during shipment. All remaining aliquots are stored at -80 °C in the icddr,b Central Biorepository, which retains custody of the biobank. Buccal-swab specimens were stored at ambient temperature in the field lab until analysis. Specimen processing, aliquoting, temperature-monitoring, transport procedures are provided in S1 Appendix (Section 2: Sample Processing and Transport). Specimen-processing was comprised of vortexing, centrifugation, and aliquoting together with the pre- and post-centrifugation appearance of aliquots shown in S3 Fig. Specimen were transferred from the field laboratory in Ukhiya, Cox’s Bazar to the central biorepository at icddr,b, Dhaka, with cold-chain condition. The complete biospecimen pathway from collection, processing through storage, transport, and biobanking is illustrated in S4 Fig. At the central biorepository, specimens were managed using barcode-based identification, predefined freezer-rack-box-position mapping, chain-of-custody documentation, and linked metadata to support specimen integrity and traceability. Further details on long-term storage, specimen tracking, and preservation across handling stages are provided in S1 Appendix (Section 3: Long-term storage and biobank) and S3 Table.

### 3.5 Minimizing degradation risks

The risk of sample degradation before analysis was addressed through cold-chain maintenance, timely processing, contamination-prevention measures, and adherence to standard operating procedures across collection, labeling, processing, transport, and storage. Detailed measures are provided in S1 Appendix (Section 4: Minimizing degradation risks), and the key quality-assurance factors are illustrated in S5 Fig.

### 3.6 Ethical approvals and informed consent

Ethical approval was obtained from the Institutional Review Boards of icddr,b (Protocol PR-22064) and New York University (Protocol FY2021-4875). Informed consent was obtained before enrollment and at every visit thereafter. Pregnant women and husbands, including married participants younger than 18 years, provided their own consent. For children aged 3-5 years and infants, parents or legal guardians provided consent, with study-specific procedures used to support comprehension, voluntariness, confidentiality, and documentation of consent. Due to high rates of illiteracy informed consent procedures were conducted orally and after ensuring full comprehension of the study information, consent was documented through either the participant’s signature or thumb impression. A copy of the signed consent form was provided to each participant.

## 4 Implementation records and adaptations

Operational barriers and adaptations were documented throughout implementation using direct observations by field supervisors, feedback from medical technologists during specimen-collection visits, end-of-day discussions, and debriefing sessions. Supporting information was drawn from supervisory records, operational registers, temperature and supply logs, device and data-correction logs, and biospecimen records. Barriers, responses, and implementation dates were categorized across seven operational domains and refined against field records. Major challenges were reviewed by the field manager and principal investigators, and discrepancies were resolved by rechecking source records and consulting relevant team members. These records were used descriptively to characterize implementation challenges and adaptations; they were not collected as part of a prospective comparative evaluation of individual mitigation strategies.

## 5 Results

### 5.1 Implementation challenges and mitigation strategies

Field-based biobanking in the Rohingya camps required both biospecimen quality assurance and operational resilience. Challenges and adaptations were organized across seven domains: logistics; cold chain, supply, power, and communication; environmental and infrastructural conditions; technical and data management; clinical and biospecimen collection; cultural and ethical considerations; and operational and human resources. Table 1 provides the detailed challenge-by-mitigation matrix. The narrative below emphasizes the cross-cutting implementation lessons that affected the field-to-biobank pathway rather than repeating each table entry.

**Table 1.** Summary of Implementation Challenges and Corresponding Mitigation Strategies

| **Challenge Type** | **Specific Challenges** | **Description** | **Mitigation** |
|---|---|---|---|
| **Logistical** | 1. Household access: difficult terrain across scattered camp and host communities 2. Restricted camp access and checkpoints 3. Timely transfer of samples between households and lab 4. Temperature fluctuation during movement | Scattered households in low-lying, hilly and mid-hilly camps required movement through muddy roads, narrow footpaths, bamboo scaffolding and security checkpoints. Heat, humidity and transit delays increased field safety risk and threatened sample integrity. | 1. One team bus is allocated for each camp and household sampling route and access planning. 2. Fixed daily sampling cut-off time (from 20 July 2023) 3. Cool boxes with temperature monitoring and backup ice packs. 4. Liquid nitrogen for small and emergency shipments; -20 °C freezer van for bulk amounts shipment. 5. 9x9 grid boxes, gel packs, 30-min temperature logs, and immediate storage at -80°C in the central biorepository. |
| **Cold-chain, Supply, Power and communication** | 1. Electricity interruption 2. Freezer and ice-pack instability 3. Urgent supply gaps 4. Generator failure 5. Poor mobile network in selected camps | Frequent power outages, poor insulation of the cool box, and repeated opening impaired freezing capacity and ice stability. Procurement, team coordination, and reporting were affected by the limited availability of supplies locally and poor network coverage. | 1. - 20°C support freezer was stood by for sample storage during temperature fluctuations (9 Aug 2023). 2. 48-hour ice pack rotation and SOP for cool-box sealing/limited opening (both from 29 Jul 2023). 3. Local supplier network, express courier/COD, item forecasting, and inventory checking. 4. Generator/electricity checklist and high-capacity water-cooled generator. 5. Recommended strong network operating system and on-site supervisors in low-connectivity camps. |
| **Environmental and infrastructural** | 1. Heatwaves/dehydration risk 2. Dengue in rainy season, slippery roads, injuries 3. Floods, cyclones and landslides 4. Limited biological-waste disposal support | Access and mobility were hampered by severe weather, particularly in low-lying and hilly areas. Very few structured waste-management facilities and insufficient segregation led to contamination and environmental exposure. | 1. Field operations were scheduled outside peak heat, heavy rain, flood, cyclone, and landslide seasons. 2. Provide ORS, sun protection, mosquito repellent, and first aid kits. 3. Study physician readiness, supportive leave, and basic aid for illness and injury. 4. Infectious waste is chemically segregated in labeled bags, and transferred through the Upazila Health Complex or permitted methods |
| **Technical and data-management** | 1. Freezer, generator, and logger malfunction. 2. Moisture/rain-related device failure. 3. Device charging and workflow disruption. 4. Internet/app errors and synchronization risk. | Equipment function, cold-chain monitoring, and sample preservation were at risk due to workflows relying on power and moisture during the rainy season. Batch uploads and manual checks caused risk of duplicate records, missing records and delayed transfer to the server. | 1. High-capacity generator system for power backup. 2. Devices with transparent protective coverings and moisture control. 3. Additional data loggers/equipment and regular checks of operation. 4. Reliable broadband in field office. 5. Daily data review, device-server parity check, upload confirmation and error documentation before the following cycle. |
| **Clinical and bio-specimen collection** | 1. Morbidity/comorbidity. 2. Infection-control concern. 3. Adult saliva: betel nut, dryness, viscosity and contamination. 4. Child saliva: oral injury, weeping, gagging, clenching, vomiting and low yield. | Adult chronic/acute disease and infant symptoms led to delayed visits, refusals and resampling. Betel-quid residue and dry mouth reduced the saliva quality, while child discomfort and caregiver worry heightened the likelihood of incomplete collection. | 1. Specimens were processed in a BIOBASE biosafety cabinet, maintaining BSL-2 precautions and PPE use. 2. Rescheduling and referrals flexibility following illness/recovery. 3. Instructions on pre-visit hydration and avoidance of betel-nut and sugary drinks (started 15 May 2023). 4. Private calm setting, rinsing/gargling, 10-min rest/equilibration, stop collection if bleeding or discomfort; reschedule after recovery and lab centrifugation/sediment removal when needed. Infant swabs 30 min after feeding; pause during distress; discard contaminated swabs. |
| **Cultural and ethical** | 1. Rohingya-Bangla language barrier 2. Rumors and mistrust about samples and child harm 3. Gender sensitivity 4. Expected direct medical benefit 5. Confidentiality, consent and protection of vulnerable groups. | Insufficient Bangla proficiency, fear in the use of biological specimens, trauma experiences, lower literacy levels, household gender norms and prayer/meal routines could affect understanding, comfort, voluntariness and participation. | 1. Local bilingual enumerators interpreted procedures and rapport building. 2. Sterile single-use kit demonstration and explanation of safety, permissions and long-term study purpose. 3. Female enumerators and supervisors for female participants, together with gender-sensitive training. 4. Deidentified/encrypted data and samples with authorized access only. 5. Community sensitization, native-language consent, time to consult family, right to withdraw and flexible respectful scheduling. |
| **Operational and human resource** | 1. Skilled medical technologist recruitment 2. Female med tech limitation locally. 3. Staff turnover and delayed replacement 4. Retention in remote fields, safety considerations, and accommodation requirements. | Many of the medical technologists were from outside of Ukhiya, who needed training in research methodologies, use of different types of equipment, collection of biological samples and operation of digital systems. The resignation at such a critical phase put the continuity of operations and the timelines for field work at stake. | 1. Implement phased recruiting that includes a small buffer for over-recruitment. 2. Accommodation and food for a short period, internet and onboarding logistics. 3. Formal instruction on techniques, equipment, sample, data collecting and field testing prior to deployment. 4. Supervised carefully, safety response, regular check-ins, and support for medical or emergency leave. 5. Deploy only when proven qualified. |

We had major cold chain issues in the initial phases of implementation, and this resulted in several changes in equipment and practices. Initially, power disruptions interfered with ice-pack production and limited freezer efficiency. The generator had broken down after working long hours, and the cool boxes had temperature fluctuations due to frequent opening and ice melting. To this end, we increased freezer capacity, introduced a 48-hour ice-pack rotation, strengthened cool-box protocols, replaced the malfunctioning generator with a high-capacity unit, and applied multiple communication methods and on-site supervision in a low-connectivity area. These adjustments were pragmatically implemented as challenges emerged, and temperature recordings provided an ongoing assessment of the system’s efficacy.

Participant-facing collection required adaptations that were specific to saliva and to repeated household sampling. Betel-nut chewing was common, especially among husbands, and was associated with dry mouth, discoloration, particulate matter, and delays in obtaining acceptable saliva specimens. Low salivary flow, nausea or discomfort among mothers, and crying, clenching, gagging, or vomiting among infants also affected collection. Further, participant morbidity sees in (S4 Table), posed challenges to specimen collection, acute symptoms were common across study visits, including colds and flu (43.1%), fever (32.6%), and headaches (23.7%), and chronic or stigmatizing conditions such as hepatitis (2.6%) were also reported. These conditions sometimes prevented participants from providing specimens or engaging in study activities during household visits, and concerns related to stigmatizing conditions sometimes reduced willingness to participate. The team responded with pre-visit preparation instructions, hydration and rest for participants when needed, flexible scheduling and repeat visits, reassurance about confidentiality and secure handling of data, calm and private collection settings, and pediatric swabbing procedures that allowed collection to pause when infants became distressed. Samples with visible discoloration or particulate matter were managed according to laboratory procedures, including centrifugation and sediment removal when appropriate.

Biological samples were collected at the participants’ homes, and their long-term storage was required for future molecular analysis. Thus, the appropriate consideration of social and ethical aspects became an inherent part of technical quality management. Language barriers, concerns about biological samples, gender norms, anxieties about harm to children, and rumors and expectations of quick medical benefits could affect comprehension and participation. Throughout visits, we implemented local bilingual enumerators, female staff for female participants, community sensitization, demonstrations of sterile single-use specimen collection materials, explanations of the study goal and sample storage, and private individual consent. Participants were informed of the voluntary nature of their participation and that samples and data were de-identified and available only to authorized personnel. These practices viewed consent and trust-building as longitudinal processes rather than one-time events.

Operational continuity also depended on staffing and data systems. Recruiting and retaining trained medical technologists, particularly women, was difficult in rural Ukhiya, and staff turnover could interrupt collection during critical follow-up periods. The project used phased recruitment, a modest staffing buffer, structured technical training, competency-based field testing, logistical support for staff recruited from outside the area, and close supervision. At the same time, spare devices, routine functionality checks, protected equipment, broadband at the field office, daily reconciliation of device and server records, and documented error resolution were used to reduce data loss and maintain traceability between field records and stored specimens.

### 5.2 Operational performance indicators

Across 15,351 saliva collection attempts, 14,828 (96.6%) were successful. The biorepository held 40,174 saliva aliquots: 39,598 from successful collections and 576 retained from unsuccessful collections in which the full complement was not obtained (See S5 Table). Of 6,848 buccal-swab collection attempts, 6,720 were successful, for an overall success rate of 98.1% (Table 2). Saliva collection success ranged from 94.0% among pregnant women at recruitment to 99.1% among mothers at the 6-month follow-up; success among infants was 95.0% at 28 days and 95.3% at 6 months. Buccal-swab collection success ranged from 96.4% among husbands to 99.7% among infants at 28 days. Unsuccessful collections were primarily associated with recent betel-nut chewing, visible blood contamination, oral injury, dry mouth or low saliva production, refusal, or insufficient specimen volume.

**Table 2.** Success rate of sample collection among study participants

| **Sample type** | **Pregnant women 2888(%)** | **Husband 851 (%)** | **EY-Child 525 (%)** | **3rd trimester 1375 (%)** | **28-day follow-up Mother 2575 (%)** | **28-day follow-up Child 2584 (%)** | **6-month follow-up Mother 2527 (%)** | **6-month follow-up Child 2551 (%)** |
|---|---|---|---|---|---|---|---|---|
| **Saliva** |  |  |  |  |  |  |  |  |
| Successful | 2716 (94.04) | 826 (97.06) | N/A | 1358 (98.76) | 2540 (98.64) | 2455 (95.01) | 2502 (99.01) | 2431 (95.30) |
| Unsuccessful | 172 (5.96) | 25 (2.94) | N/A | 17 (1.24) | 35 (1.36) | 129 (4.99) | 25 (0.99) | 120 (4.70) |
| **Buccal swab** |  |  |  |  |  |  |  |  |
| Successful | 2806 (97.16) | 821 (96.36) | 516 (98.29) | N/A | N/A | 2577 (99.73) | N/A | N/A |
| Unsuccessful | 82 (2.84) | 30 (3.64) | 09 (1.71) | N/A | N/A | 7 (0.27) | N/A | N/A |

Cold-chain performance improved substantially over the study period (Fig 2). Among 15,351 saliva collection attempts, post collection field storage temperature was documented for 15,165 samples, including low-volume samples retained from unsuccessful collections. Overall, 90.3% of documented temperatures were within the 2-8°C target range. Of 15,104 samples, 86.0% of laboratory-arrival temperatures were within range; temperature was not documented for 186 attempts at field storage and for 247 at laboratory arrival (including these 186), mainly during February-July 2023.

**Fig 2.**
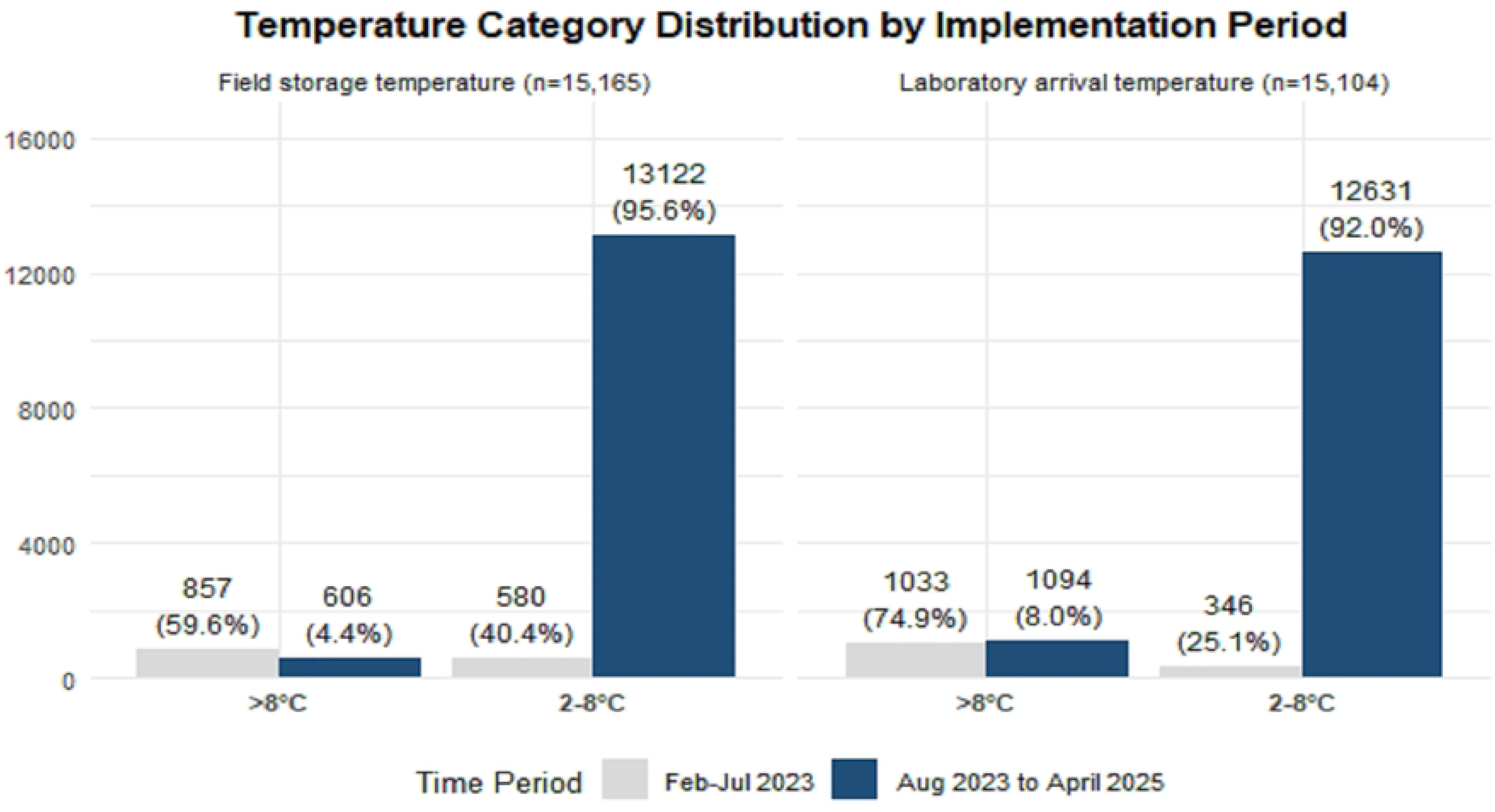
Cold-chain compliance during field storage and arrival at the field laboratory, Cox’s Bazar, Feb 2023-Apr 2025. Recurring participant-level barriers and the frequency of delayed or repeated oral-specimen collection are presented in S1 Table. Betel-nut chewing was the most common recurring barrier during maternal visits (35.4-44.4%) and was particularly common among husbands (77.2%). Other recurring issues included oral injuries (1.8-5.8%) and visible blood contamination (0.5-1%). These constraints resulted in repeat visits across maternal rounds (n=21-52, depending on visit) and among husbands (n=55), illustrating the additional field effort required to obtain acceptable specimens when participant preparation or oral conditions interfered with collection. Pre-analytical participant factors recorded before collection are summarized in S2 Table. Behaviors within 60 minutes of sampling were rare (≤1.1% of attempts), suggesting good adherence to pre-collection instructions, whereas medication use within 12 hours (21.7%) and tobacco use on the day of sampling (8.2%) were more frequent, with tobacco use concentrated among husbands (57.6%). Overall, 2.7% of values were missing at the outset of the study.

Because major cold-chain adaptations were introduced in response to problems identified during the first months of implementation, performance was summarized separately for the early implementation period (February-July 2023 N=1,556) and the subsequent implementation period (August 2023-April 2025; N=13,795). Performance improved markedly after these adaptations. The proportion within 2-8°C increased from 40.3% to 95.6% for field storage and from 25.1% to 92% at laboratory arrival. Correspondingly, excursions above 8°C declined from 59.6% to 4.4% for field storage and from 74.9% to 8% at arrival. Temperature was within the 2-8 °C target range at both field storage and laboratory arrival for 12,977 of 15,351 saliva collection attempts (84.5%).

## 6 Discussion

This study demonstrates the feasibility and operational performance of a large-scale, longitudinal, household-based field-to-biobank system in a humanitarian setting. Across 15,351 saliva and 6,850 buccal-swab collection attempts, collection success reached 96.6% and 98.1%, respectively, while 84.5% of saliva collection attempts ultimately yielded specimens meeting predefined cold-chain compliance criteria. Compliance improved markedly over implementation: field-storage compliance increased from 40.3% during the early implementation period to 95.6% subsequently, while laboratory-arrival compliance increased from 25.1% to 92.0%. The principal contribution of this study, however, is not any individual collection technique or mitigation strategy, but evidence from the operation and iterative adaptation of an integrated field-to-biobank pathway under humanitarian constraints. Together, the findings demonstrate that specimen usability depends on the full system from participant preparation and household collection through processing, temperature control, transport, traceability, and long-term storage. Participant-facing adaptations were particularly important for maintaining collection success. Betel-nut chewing, variable salivary flow, participant illness and availability, and infant distress created recurring barriers that could not be solved by laboratory procedures alone. Pre-visit instructions, flexible scheduling, repeat household visits, and age-appropriate collection procedures were therefore built into field operations. Despite standardized pre-visit instructions delivered by phone to avoid pre-analytical confounders, some exposures could not be fully prevented, notably medication use within 12 hours (21.7% of attempts), largely reflecting participants’ health needs, and tobacco use on the day of sampling (8.2%), which was concentrated among husbands (57.6%). Pulford et al. reported that approximately 31% of 1,468 saliva samples collected across global clinical studies had a low volume of 0.5 ml rather than the recommended 2 ml, with lower downstream genotyping success in inadequate-volume samples [22]. Nunes and colleagues similarly demonstrated that saliva collected from 4,110 adolescents in the 1993 Pelotas birth cohort yielded DNA of high quantity and quality, with assay success up to 98% in the quality-control subsample[23]. The present findings extend this feasibility evidence by showing that repeated household saliva collection can be sustained across pregnancy and early infancy in a humanitarian setting when re-attempts and participant preparation are anticipated as part of the protocol rather than treated as exceptional failures.

The clearest evidence of adaptive system improvement was observed in cold-chain performance. Early temperature excursions revealed vulnerabilities related to local environmental conditions, transport constraints, freezer capacity, and power instability. Following iterative changes in freezer backup, ice-pack rotation, generator capacity, transport procedures, and monitoring, documented field-storage compliance increased from 40.4% to 95.6%, while arrival-temperature compliance increased from 25.1% to 92.0%. Because adaptations were introduced concurrently in response to emerging operational problems, the observed improvement cannot be causally attributed to any individual change or to the adaptation package as a whole. Nevertheless, the temporal pattern demonstrates that substantial gains in cold-chain performance were achievable within this setting and is consistent with the value of redundancy, continuous monitoring, and rapid operational response across multiple components of the system. Comes et al. similarly showed how technology and monitoring information can strengthen planning and operational decision-making in humanitarian cold chains [24], while implementation research in Cox’s Bazar has emphasized experienced local partners, flexible procedures, and rapid response to changing access and operational conditions [25].

A second cross-cutting lesson was that social infrastructure was as important as laboratory infrastructure. Language differences, rumors concerning biological samples, gender norms, and expectations of direct medical benefit had the potential to affect participation, comprehension, and follow-up. Local bilingual enumerators, gender-sensitive staffing, community sensitization, kit demonstrations, and repeated explanations of biospecimen storage, confidentiality, voluntariness, and withdrawal were therefore embedded throughout implementation. Martínez and Ruelas-Thompson found that saliva collection among mixed-status Latinx families depended on bilingual engagement, culturally responsive communication, and confidentiality protections [26]. Ngwenya et al. likewise identified challenges in participant understanding of genetics and future sample storage in a South African community biobank [27]. Together, these findings support treating consent and trust-building as ongoing processes in longitudinal biospecimen research, particularly where participants face displacement, structural vulnerability, or limited familiarity with biobanking and future-use research.

A central implication of these findings is the distinction between context-specific operational solutions and potentially transferable implementation principles. Solutions such as majhi-supported navigation, camp-specific permissions, freezer vans, generator backup, local-language staffing, and betel-nut preparation guidance emerged from the particular social, geographic, and infrastructural conditions of the Rohingya camps and host communities. By contrast, more transferable principles include designing redundancy into the cold chain, integrating participant-facing and laboratory-facing workflows, monitoring pre-analytical performance in real time, planning for repeated collection attempts, and adapting consent and communication across longitudinal follow-up. Future biospecimen studies in humanitarian settings should document contextual adaptations, equity concerns, and operational learning alongside simple feasibility outcomes [28]. Such documentation will allow better assessment of implementation costs, long-term sustainability, and downstream analytical performance across diverse settings, and facilitate cumulative learning and scientific discovery [18].

## 7 Limitations

This study has several limitations. First, it was implemented in a single humanitarian setting, and the specific operational solutions may not generalize to contexts with different regulatory frameworks, security conditions, climates, infrastructure, or health-system capacity. Second, adaptations were introduced pragmatically in response to field conditions rather than prospectively assigned or tested in a formal implementation-effectiveness design. Improvements over time, including the marked increase in cold-chain compliance, therefore cannot be causally attributed to any individual mitigation strategy. Third, operational records were collected primarily to support implementation rather than as a standardized qualitative dataset, so some challenges, adaptations, and decision processes may have been documented more completely than others. Field disruptions, occasional household mis-listing, staff turnover, transport constraints, and protocol-window deviations also contributed to incomplete data capture and procedural variability. Linguistic diversity and translation may have resulted in residual misunderstanding despite bilingual support. Finally, the study prioritized minimally invasive saliva collection to support repeated household sampling. Operational performance and pre-analytical requirements may differ for other biospecimen types, particularly those requiring more invasive collection or different processing and preservation procedures.

## 8 Conclusion

This study demonstrates that large-scale longitudinal biospecimen collection and biobanking can be implemented with high collection success and sustained pre-analytical quality in a complex humanitarian setting. Experience in Rohingya refugee camps and surrounding host communities also shows that successful biospecimen research depends on more than a technically sound collection protocol: it requires an integrated field-to-biobank system capable of identifying operational failures, monitoring performance, and adapting to changing cultural, logistical, environmental, and infrastructural conditions. Although the effectiveness of individual adaptations cannot be inferred from this observational implementation study, the marked gains in cold-chain performance over time demonstrate what was operationally achievable as the system evolved. Designing for redundancy, integrating participant-facing and laboratory workflows, monitoring pre-analytical performance, anticipating repeated collection attempts, and treating consent and community engagement as longitudinal processes may provide transferable principles for expanding rigorous biomarker and molecular research among displaced and other populations that remain underrepresented in such research.

## Data Availability

The datasets generated and/or analyzed during the current study are de-identified due to the sensitivity of the data. The data are available upon reasonable request from the Research and Clinical Administration and Strategy (RCAS) at icddr,b.

## Supporting Information

**S1 Appendix. Supplementary methods.** Detailed methodological descriptions in four sections: (1) Specimen Collection and Procedure; (2) Sample Processing and Transport; (3) Long-Term Storage and Biobank; (4) Minimizing Degradation Risks.

**S1 Fig. Schedule of biospecimen and health indicator collection across study cohorts and follow-up visits.**

**S2 Fig. Study sampling approach strategy outline.**

**S3 Fig. Specimen processing and comparison of saliva aliquots pre- and post-centrifugation.**

**S4 Fig. Operational Workflow for Human Biospecimen Collection, Processing, and Storage in Biobanking.**

**S5 Fig. Key factors of minimizing degradation risk.**

**S1 Table. Detailed recurring barriers and follow-up outcomes for oral specimen collection.**

**S2 Table. Pre-analytical participant factors recorded before specimen collection, by participant group and visit.**

**S3 Table. Specimen preservation guidelines.**

**S4 Table. Disease prevalence of the study populations at different time points.**

**S5 Table. Distribution of saliva aliquots by participant group, visit and collection outcome.**

## Abbreviation

FDMN: Forcibly Displaced Myanmar Nationals
R: Recruitment
EY: Early Years
PPE: Personal Protective Equipment
POC: Point of care
SOP: Standard Operating Procedure
LN: Liquid Nitrogen
BP: Blood Pressure
Hb: Hemoglobin
DNA: Deoxyribonucleic acid
RNA: Ribonucleic acid
BSL: Biosafety levels
RPM: Revolutions Per Minute
MUAC: Mid-Upper Arm Circumference
RRRC: Refugee Relief and Repatriation Commissioner
CIC: Camp-in-Charge
SIM: Subscriber Identity Module
IRB: Institutional Review Board
ERB: Ethical Review Board

## Declarations

### Consent for publication

Not Applicable

### Author Contribution

**Conceptualization:** Eamam Hossain, Alice Wuermli, Fahmida Tofail.

**Data curation:** Eamam Hossain, Md Sajjadur Rahman, Md Mukter Hossain.

**Formal analysis:** Eamam Hossain, Md Mukter Hossain, Mahbub Elahi.

**Funding acquisition:** Alice Wuermli, Fahmida Tofail.

**Investigation:** Eamam Hossain, Elisa Ugarte, Md Sajjadur Rahman, Goutam Kumar Dutta, Bharati Roy, Md Shakil Ahamed.

**Methodology:** Eamam Hossain, Elisa Ugarte, Mary Caroline Hiott, Alice Wuermli, Fahmida Tofail.

**Project administration:** Md Sajjadur Rahman, Kazi Istiaque Sanin, Alice Wuermli, Mary Caroline Hiott, Fahmida Tofail.

**Resources:** Md Sajjadur Rahman, Alice Wuermli, Fahmida Tofail.

**Software:** Eamam Hossain, Mahbub Elahi, Md Mukter Hossain.

**Supervision:** Md Sajjadur Rahman, Elisa Ugarte, Mary Caroline Hiott, Md Shakil Ahamed, Kazi Istiaque Sanin, Alice Wuermli, Fahmida Tofail.

**Visualization:** Eamam Hossain, Md Mukter Hossain, Mahbub Elahi.

**Writing -original draft:** Eamam Hossain, Md Shakil Ahamed, Fahmida Tofail.

**Writing -review & editing:** Elisa Ugarte, Mary Caroline Hiott, Alice Wuermli, Md Shakil Ahamed, Md Sajjadur Rahman, Goutam Kumar Dutta, Bharati Roy, Kazi Istiaque Sanin, Fahmida Tofail.

## Acknowledgments

The authors are grateful to all medical technologists and the study team who assisted with the study. We also sincerely appreciated Lizzie Goodfriend at New York University for her invaluable support in coordinating project activities. We acknowledged the use of Scite.ai for language refinement.

